# Strengthening the Capacity to Support People in Psychological Distress: A Large-Scale Evaluation of the German “Helping in Mental Distress (HSN)” Program

**DOI:** 10.64898/2026.12.17.26370725

**Authors:** Marina Scheele, Julia Weber, Isabelle Rausch, Jakob Klein, Eileen Bayer, Christiane Kerbeck, Susanne Staudinger, Roger Schmidt, Peter Kreuzer, Berthold Langguth

## Abstract

**Background:** „Helping in Mental Distress“ (HSN) is a brief, low-threshold, structured and evidence-informed psychological first aid program that provides knowledge and skills to lay people to recognize mental health problems, provide initial support, and guide individuals to professional help. On the basis of promising results from a preliminary evaluation of the program in a smaller sample, we now aimed to assess the efficacy of the HSN course in a larger population.

**Methods:** A total of 3085 participants in HSN courses completed a specifically designed self-report questionnaire (HSN Questionnaire) before and after the course, which assessed aspects of confidence to help, willingness to help, mental health literacy and stigma. Pre-post changes were assessed via paired-samples t-tests. To examine overall effects, we conducted a single repeated-measures ANOVA across all 12 items, including age, group and gender, as between-subjects factors. To control for unspecific effects of repeated completion of the questionnaire, 82 participants completed the questionnaire twice without attending an HSN course.

**Results:** Most of the participants were female (72,1%) and relatively young (73,6% ≤ 50 years). After the course, significant improvements were observed across all but one item, both in pre-post comparisons and in comparison with the group without intervention. Effect sizes were large for most items, particularly for items assessing confidence to help. Age- and gender-related differences in changes were generally small, with isolated item-specific interactions. Third-order interactions were negligible, suggesting largely consistent patterns of change across demographic groups.

**Conclusions:** The improvements observed after course participation provide promising evidence for the potential of HSN to strengthen participants’ capacity to support people in psychological distress. Future research should validate the assessment measures, examine the sustainability of these changes through follow-up assessments, and explore strategies to reach older adults and men more effectively.

**Trial registration:** DRKS - German Clinical Trials Register. Retrospectively registered (27.03.2026). DRKS-ID: DRKS00039774

## Background

The prevalence of mental disorders is increasing worldwide, and in 2023, mental disorders were the fifth leading cause of disability-adjusted life years (DALYs), rising from twelfth place in 1990 [1]. They also became the leading cause of years lived with disability (YLDs) compared with second place in 1990. Reflecting these developments, the authors of the Global Burden of Disease Study 2023 concluded: “*Additionally, we need more coordinated and inclusive policies to reduce the burden through early treatment and prevention, tailored to sex and age differences across locations*” [1]. The importance of preventive approaches has likewise been emphasized across a wide range of publications. In Germany, for example, this has recently been highlighted by the *Masterplan Prevention* of the *Bavarian State Ministry of Health, Care and Prevention (StMGP)* and by the *German Society for Psychiatry, Psychotherapy and Psychosomatics* (DGPPN) [2–4].

One preventive strategy is the implementation of psychological/mental health first aid programs, which train laypersons on how to support individuals in their social environment who experience psychological distress. Substantial evidence suggests that concepts *such as Mental Health First Aid (MHFA)* [5] or *Psychological First Aid (PFA)* [6] are associated with positive changes in knowledge, attitudes, and behavioral intent and with reductions in stigma [7, 8]. In Germany, a low-threshold program called *Helping in Mental Distress (HSN)* has been developed at the University of Regensburg in recent years [9]. HSN differs from existing programs in two key aspects. First, it adopts a highly accessible blended-learning format, combining a two-hour training session with a subsequent self-paced e-learning course of approximately one hour on a dedicated HSN platform. Second, rather than focusing on specific mental disorders, an emotion-centered approach is used. On the basis of promising results from a preliminary evaluation of this program in a group of 120 students [9], we aimed to assess the efficacy of HSN courses in a substantially larger sample with a specific emphasis on the age and gender of the participants.

### The HSN program

The HSN program consists of two consecutive parts: a two-hour facilitator-led course, followed by a self-paced e-learning course on a digital platform developed specifically for HSN. The courses are manualized with many interactive elements, encouraging participants to contribute examples, ask questions, and reflect on their own experiences. These interactive elements have been shown to enhance training effectiveness [10]. The courses are offered either face-to-face or online, last approximately two hours and are delivered to groups of 10–20 participants by trained HSN facilitators. Although courses are based on a standardized structure, facilitators adapt the content and methods to the needs and concerns emerging within each group. HSN facilitators undergo a structured multiphase training process consisting of a three-day in-person seminar, observation of at least two courses led by experienced facilitators, leading a full course under supervision, and a final certification meeting. To ensure ongoing quality, certified facilitators are required to conduct at least four courses per year and participate in quarterly supervision sessions.

The acronym HSN not only refers to *Helfen in Seelischer Not* (“Helping in Mental Distress”) but also serves as a mnemonic for the three core steps of the program: *Hinschauen* (“hear”), *Sprechen* (“speak”), and *Netzwerken* (“network”). Although *Hinschauen* would more literally translate as “looking”, we deliberately retain “hear” in the English version to preserve the HSN acronym. Importantly, *Hinschauen* is not intended to refer to the sensory act of seeing or hearing but rather to the broader notion of turning toward another person, noticing their distress, and being willing to engage with it. These three steps form the central components of the HSN course and are addressed in detail throughout the training.

The first step, “hear”, is about assessing the overall situation and acknowledging the challenging circumstances experienced by the other person. Drawing on an emotion-focused approach, the HSN program specifically addresses three emotions commonly encountered in crisis situations: anger, fear, and grief/sadness. The participants are introduced to identifying the leading emotional state, its function and the underlying need it points to. This “hear” step also emphasizes the importance of self-care and recognizing one’s own boundaries when providing psychological first aid. The next step, “speak”, focused on actively listening to the person in distress and initiating and maintaining a supportive conversation. Participants learn how needs depending on their emotional state can be appropriately addressed in a supportive first-aid interaction. The third step, “network”, emphasizes that first aiders are not solely responsible for supporting a person in psychological distress. Like conventional first aid training, in which first responders are encouraged to seek assistance from bystanders or contact emergency services, the HSN program highlights the importance of involving additional sources of support. Potential sources of informal social support, such as family members, friends, and teachers, are discussed, and professional support services, such as crisis hotlines, suicide prevention services and psychiatric and psychotherapeutic help systems, are introduced.

Following the course, participants proceed to the second part of the program, a self-paced e-learning course of approximately one hour, hosted on a dedicated HSN learning platform. The e-learning course comprises interactive, case-based materials, animated scenarios, expert videos, and a final knowledge quiz of ten questions. Completing the e-learning course and passing the quiz (passing a mark: 80% correct answers) are prerequisites for receiving a certificate of participation. Within this blended-learning design, the e-learning course is intended to reinforce knowledge and skills, facilitate transfer to everyday situations, and support continued self-directed learning beyond the two-hour course [9].

## Methods

### Procedure

The study was conducted as part of the ongoing evaluation of the HSN courses, with data collected between September 2024 and June 2026. All participants aged 18 years or older who attended the courses were invited to participate in the study and complete the questionnaire before the course. In addition, a comparison group completed the questionnaire at baseline and again approximately two hours later without receiving the intervention. Due to the course-based data collection procedure and changes in the pseudonymization process during the initial phase of the project, not all questionnaires could be unambiguously matched. Only participants for whom pre- and post-intervention questionnaires could be reliably matched were included in the analysis.

### HSN intervention

The participants took part in the HSN program, which consists of a two-hour course followed by a self-paced e-learning course on a dedicated HSN platform. To facilitate flexible participation, the two-hour course was offered either in person or online. Since previous evidence suggests that the different course formats do not result in significant differences, we did not differentiate between the course formats in the present study [9–12].

### Assessment instruments

Before the two-hour course, the participants provided their sociodemographic characteristics (age, gender, education, living situation, occupational status and number of stable relationships) and interest in the course; completed three items assessing their levels of depression, stress, and anxiety in the previous month; and indicated whether they had provided help to another person experiencing a psychological challenge within the previous six months. Before and after the course, they completed a self-report questionnaire (HSN Questionnaire) consisting of 12 items specifically developed for the evaluation of the HSN course, as shown in Table 1. In detail, the items assess confidence (Items 1 and 3) and willingness (Item 2) to help another person; competence in empathy, self-care, contact and networking (Items 4–7); stigmatization (Item 8); and mental health literacy (Items 9–12). In Item 3, a fictional case vignette is presented, adapted from the John vignette of Burns et al. [11]. The items assessing helping intentions and confidence were constructed to fit the HSN context. The stigmatization item (Item 8) was based on the Bogardus Social Distance Scale [12] and a modified version developed by Link et al. [13]. Overall, the item pool was developed by combining expert input with established theoretical frameworks [5] to ensure content relevance. Each item was rated on a five-point Likert scale ranging from 1 (strongly disagree) to 5 (strongly agree). To ensure consistency in presentation and analysis, the scores for items 9 and 10 were inverted (ranging from 5 (strongly disagree) to 1 (strongly agree)).

**Table 1:** Item labels of the HSN-questionnaire.

| ***To what extent do you agree with the following statements?*** |
|---|
| **Item 1:** Meeting a person in mental distress, I know how to handle it. |
| **Item 2:** Meeting a person in mental distress, I will help. |
| **Item 3:** *[Case Vignette]* I feel confident that I can help H. |
| **Item 4**: Meeting a person in mental distress, I can put myself in their place. |
| **Item 5:** Meeting a person in mental distress, I can take good care of myself at the same time. |
| **Item 6**: Meeting a person in mental distress, I know how to approach them and invite them to a conversation. |
| **Item 7**: Meeting a person in mental distress, I know how to refer them to another helper or support service. |
| **Item 8:** How willing would you be to be friends with H.? *[Case Vignette]* |
| **Item 9**: People in mental distress who talk about their own suicide don’t actually attempt it. |
| **Item 10**: If you fear someone might harm themselves, you should not bring it up. |
| **Item 11:** Feelings like anxiety, sadness and anger are part of life and don’t always require professional treatment. |
| **Item 12**: In a mental health crisis, it is permitted to call 110 or 112 [German emergency numbers]. |

The 12-item HSN questionnaire was administered both before and after the two-hour course. Accordingly, the present evaluation focuses exclusively on the immediate effects of the two-hour course and does not assess the additional effects of the subsequent e-learning course. Data were not collected from participants under the age of 18 or from those who did not provide consent.

### Data analysis

Pre-post changes were assessed for each item separately via paired-samples t-tests. The items were rated on a 5-point Likert scale and treated as continuous [14]. To examine overall effects and the influence of age and gender, we conducted a single repeated-measures ANOVA across all 12 items, including age group and gender, as between-subjects factors. For this purpose, participants were divided into four age groups on the basis of quartile thresholds (Q1 = [18-27 years]; Q2 = [28-39 years]; Q3 = [40-50 years]; and Q4 = [51–76]) to ensure a relatively even distribution of participants across groups. We additionally calculated itemwise ANOVAs to account for differences between items. Independent-samples t-tests were used to compare the intervention group with the comparison group. P-values were Holm-corrected for multiple testing across all analyses [15]. In the overall ANOVA, Greenhouse–Geisser correction was applied to all effects involving the factor item to account for violations of sphericity [16]. The skewness and kurtosis of the difference scores and ANOVA residuals were within commonly accepted thresholds (|skewness| < 2, |kurtosis| < 7; [17]), except for the residual skewness of Item 12 (−2.04). Given the large sample size (*N* = 3,085) and small group *SD* ratios (maximum = 1.13), parametric tests were considered sufficiently robust (Supplement, Table A1). For data analysis, we used both IBM SPSS Statistics (Version 31.0.0.0) and R Studio (2026.01.2).

## Results

### Characterization of the sample

The final sample comprised 3,085 participants (*M_age_* = 39.09, *SD* = 13.86; 2225 female, 814 male, 18 diverse, 28 not specified). The age and gender distribution of the sample are illustrated in Table 2. Most participants were employed (76.5%), 19.0% were in vocational training, higher education, or school, and 4.4% were not employed or retired. Further data about course participants are not reported here, as these variables are beyond the scope of the present paper. The comparison sample consisted of 82 participants (*M_age_* = 42.09, *SD* = 18.64; 49 female, 33 male).

**Table 2:**
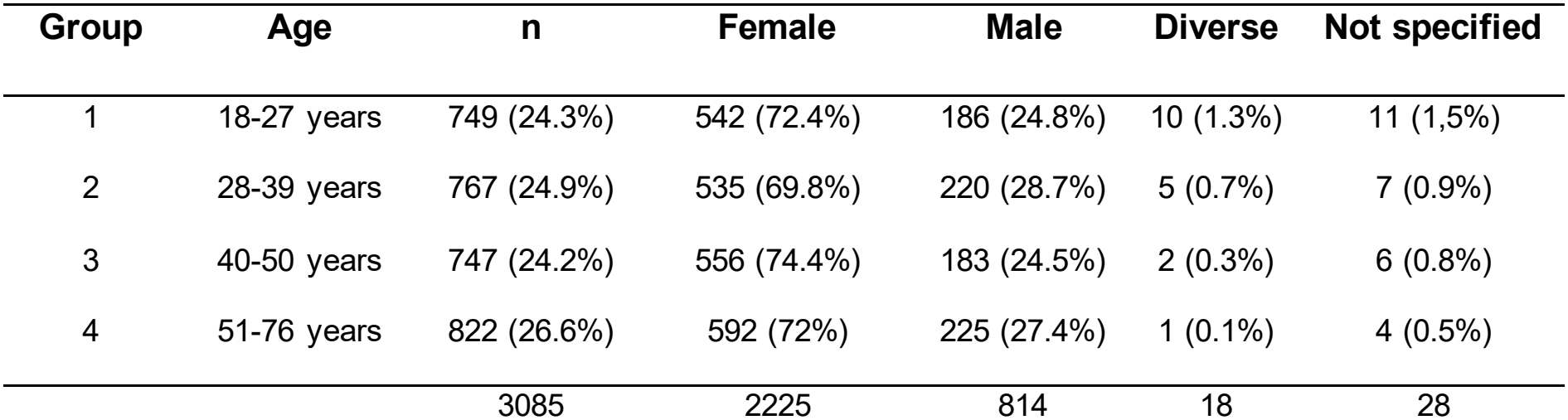
Age and Gender Distribution of Course Participants.

| **Group** | **Age** | **n** | **Female** | **Male** | **Diverse** | **Not specified** |
|---|---|---|---|---|---|---|
| 1 | 18-27 years | 749 (24.3%) | 542 (72.4%) | 186 (24.8%) | 10 (1.3%) | 11 (1,5%) |
| 2 | 28-39 years | 767 (24.9%) | 535 (69.8%) | 220 (28.7%) | 5 (0.7%) | 7 (0.9%) |
| 3 | 40-50 years | 747 (24.2%) | 556 (74.4%) | 183 (24.5%) | 2 (0.3%) | 6 (0.8%) |
| 4 | 51-76 years | 822 (26.6%) | 592 (72%) | 225 (27.4%) | 1 (0.1%) | 4 (0.5%) |
|  |  | 3085 | 2225 | 814 | 18 | 28 |

### Itemwise analysis of pre-post-changes

Descriptive statistics (means and standard deviations) were initially calculated for the pre- and post-intervention scores for each item across the entire sample (Figure 1).

**Figure 1.**
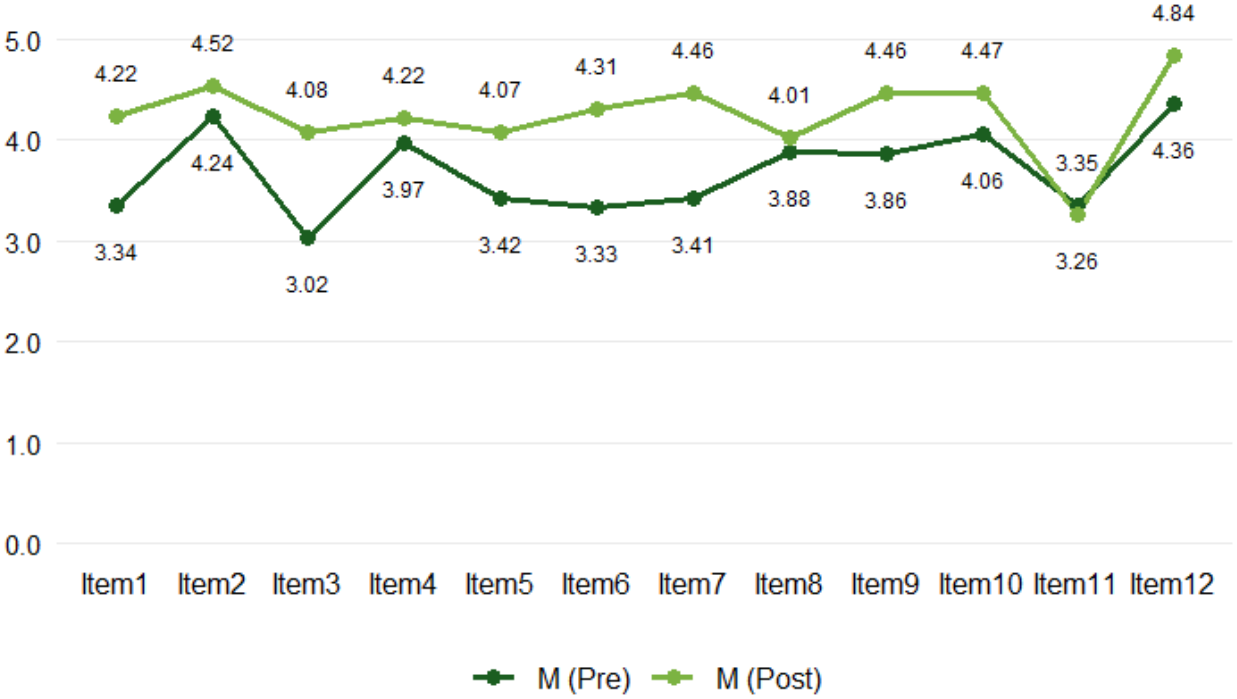
Pre-post-changes for the items

Pre-post changes were tested with paired-samples t-tests, with p-values adjusted via the Holm correction. Effect sizes are reported as Cohens *d* [18] and are also reported in Table 3. Pre- and post-course scores differed significantly for every item.

**Table 3:**
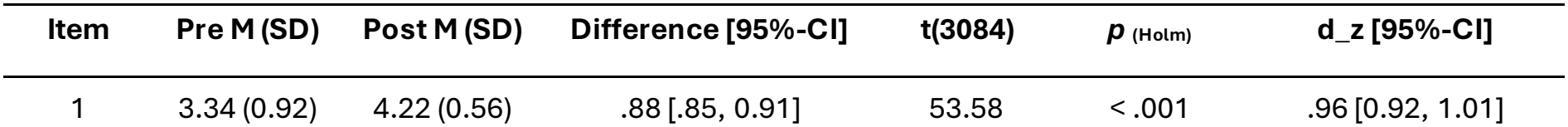
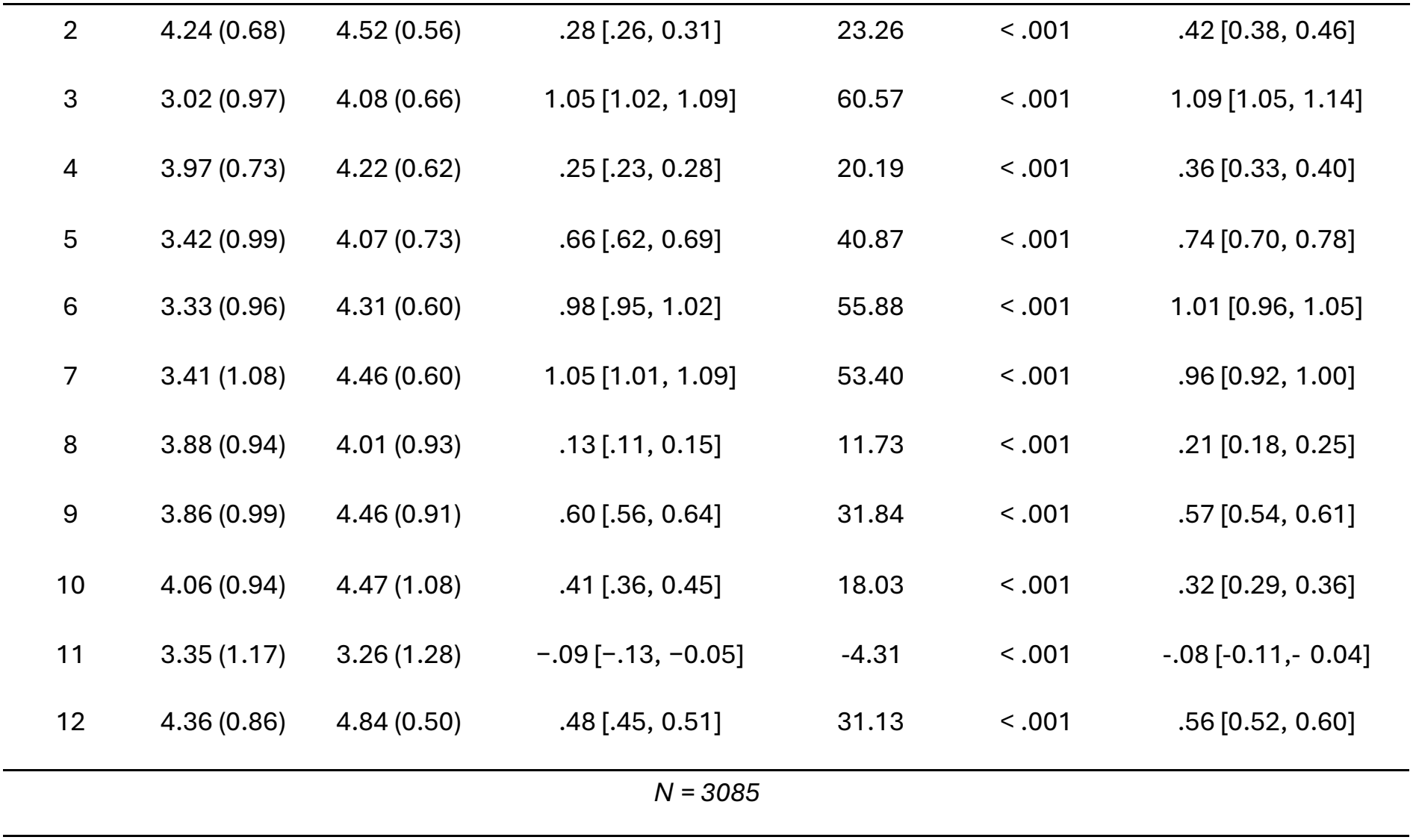
Pairwise t-test results for pre-post-change for every item (Holm-corrected, Cohen’s d effect sizes)

The greatest pre-post improvements and largest effect-sizes were observed for Item 1 (“*Meeting a person in mental distress, I know how to handle it*”), Item 3 (“*[Case Vignette] I feel confident that I can help H*”), Item 6 (“*Meeting a person in mental distress, I know how to approach them and invite them to a conversation*”), and Item 7 (“*Meeting a person in mental distress, I know how to refer them to another helper or support service*”). Meanwhile, Item 8 (“*How willing would you be to be friends with H?”*) and 11 (“*Feelings like anxiety, sadness and anger are part of life and don’t always require professional treatment”*) showed the smallest. Item 11 was the only item that significantly decreased from pre- to post-course, whereas all other items demonstrated significant improvement following the course. Notably, the belonging effect size was comparatively small (*d* = −.08 [−0.11, 0.04]). Moreover, Item 11 presented the largest standard deviations at both assessment time points.

### Itemwise ANOVAs: influences of gender and age

To examine whether the effects of the two-hour course varied by age or gender, we conducted an ANOVA for each item, including the within-subject factor time and two in between subject-factors age and gender. We divided the sample into four age groups on the basis of quartile splits, aiming for four subgroups of approximately equal size (Q1 = [18-27 years]; Q2 = [28-39 years]; Q3 = [40-50 years]; Q4 = [51–76]). Participants of diverse (*n* = 18) and non-specified (*n* =28) gender were excluded from the main gender analyses, as the resulting design would have been highly unbalanced (vs. *n* = 814 men and *n* = 2,225 women), limiting power and the stability of variance estimates. A sensitivity analysis including the diverse group as a third category did not meaningfully change the Holm-corrected effects or effect sizes (Supplement, Table A2; partial η² differences < .002). Descriptive statistics for the diverse group are given in the supplement (Table A3), which is consistent with recommendations for respecting gender diversity in psychological research by Cameron and Stinson [19], who suggest reporting descriptive statistics for less common gender categories when their sample sizes are insufficient for inferential analyses.

The itemwise mixed ANOVAs revealed a significant main effect of time for every item, which was consistent with the results of the paired-samples *t*-tests. Effect sizes for the ANOVAs are reported as partial η² values [17,20]. All results were corrected with the Holm-correction and are given in Table 4.

**Table 4:**
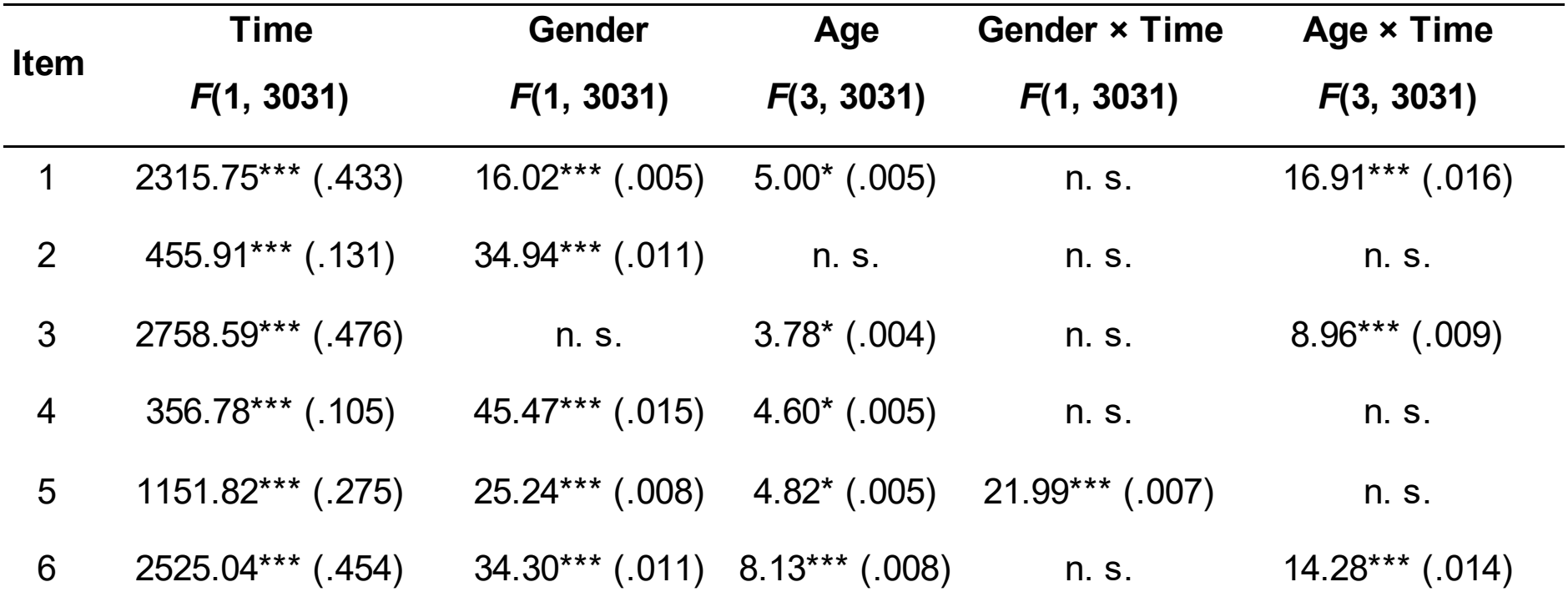
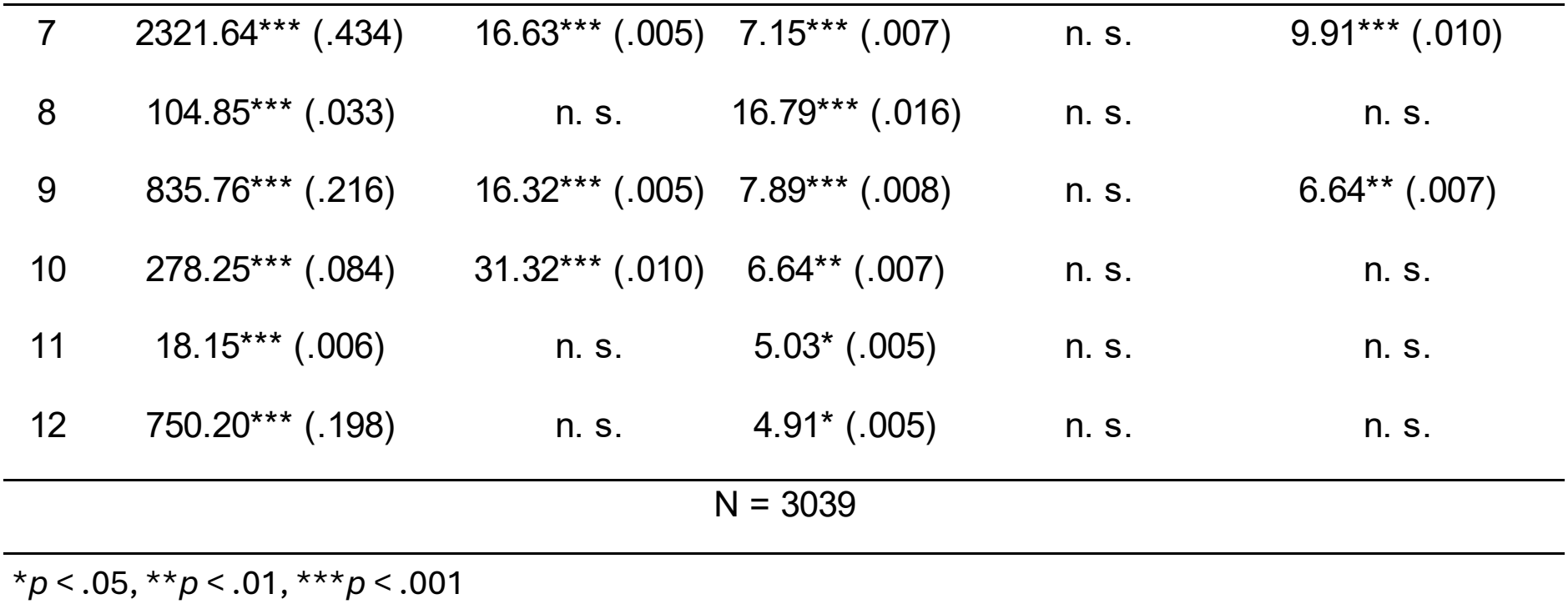
Results of itemwise mixed ANOVAs: F-values (partial η²)

| **Item** | **Time<br>*F*(1, 3031)** | **Gender<br>*F*(1, 3031)** | **Age<br>*F*(3, 3031)** | **Gender × Time<br>*F*(1, 3031)** | **Age × Time<br>*F*(3, 3031)** |
|---|---|---|---|---|---|
| 1 | 2315.75*** (.433) | 16.02*** (.005) | 5.00* (.005) | n. s. | 16.91*** (.016) |
| 2 | 455.91*** (.131) | 34.94*** (.011) | n. s. | n. s. | n. s. |
| 3 | 2758.59*** (.476) | n. s. | 3.78* (.004) | n. s. | 8.96*** (.009) |
| 4 | 356.78*** (.105) | 45.47*** (.015) | 4.60* (.005) | n. s. | n. s. |
| 5 | 1151.82*** (.275) | 25.24*** (.008) | 4.82* (.005) | 21.99*** (.007) | n. s. |
| 6 | 2525.04*** (.454) | 34.30*** (.011) | 8.13*** (.008) | n. s. | 14.28*** (.014) |
| 7 | 2321.64*** (.434) | 16.63*** (.005) | 7.15*** (.007) | n. s. | 9.91*** (.010) |
| 8 | 104.85*** (.033) | n. s. | 16.79*** (.016) | n. s. | n. s. |
| 9 | 835.76*** (.216) | 16.32*** (.005) | 7.89*** (.008) | n. s. | 6.64** (.007) |
| 10 | 278.25*** (.084) | 31.32*** (.010) | 6.64** (.007) | n. s. | n. s. |
| 11 | 18.15*** (.006) | n. s. | 5.03* (.005) | n. s. | n. s. |
| 12 | 750.20*** (.198) | n. s. | 4.91* (.005) | n. s. | n. s. |
| N = 3039 |  |  |  |  |  |

\**p* < .05, \*\**p* < .01, \*\*\**p* < .001

The results of the items mirror the *t*-test results. A main effect of age group was found for all the items except Item 2 (“*Meeting a person in mental distress, I will help*“), although these effects were small (*η²* ≤ .016). A gender × time interaction was significant only for Item 5 (“*Meeting a person in mental distress, I can take good care of myself at the same time*”), where women started lower and almost reached men’s level at post-assessment. Age × time interactions were significant for Items 1, 3, 6, 7, and 9, again with a small effect size (*η²* ≤ .016). For Items 1, 3, 6, and 7, the youngest group started lowest and the oldest group started highest, whereas all groups scored almost equally at post-assessment. Item 9 (“*People in mental distress who talk about their own suicide don’t actually attempt it.*”) showed the reverse pattern, with younger participants starting higher and older participants benefiting more, again with similar scores in all groups at post-assessment. Pre-Post trajectories are shown in Figure 2.

**Figure 2.**
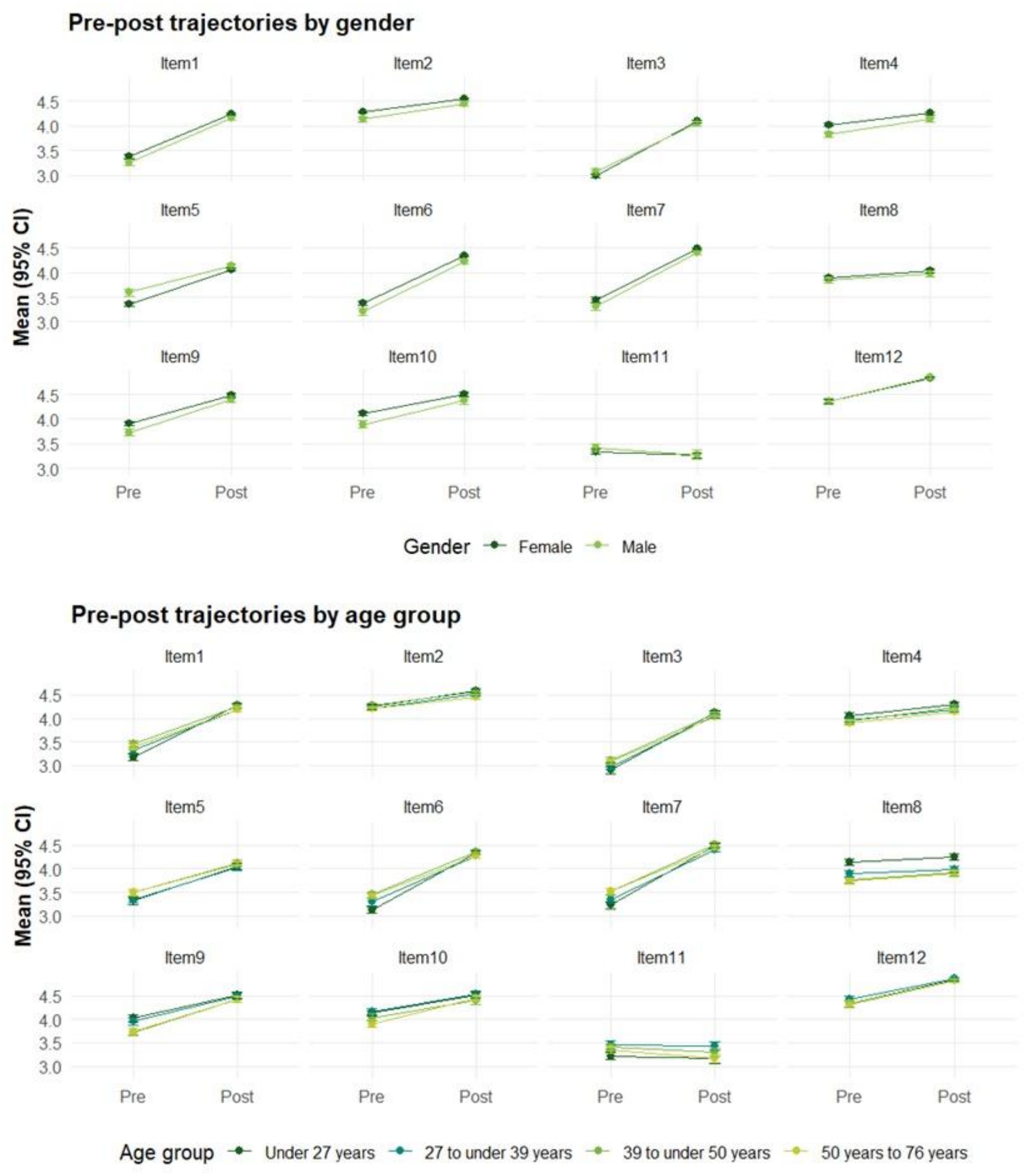
Pre-Post trajectories by gender and age group

The y-axis is truncated to facilitate visualization of differences between groups.

### Overall ANOVA: Influences of Age and Gender

In addition, we conducted a mixed ANOVA across all 12 items, with time and item as within-subject factors and gender and age group as between-subject factors. Similar to the itemwise ANOVAs, participants of diverse and non-specified gender were excluded because of highly unbalanced group sizes. A sensitivity analysis including this group for the overall ANOVA yielded largely consistent results, with only one interaction changing its significance status, while effect sizes remained very small (Supplement, Table A4, partial η² < .004). The results are reported in Table 5 (Greenhouse–Geisser-corrected; Holm-corrected *p*-values).

**Table 5:** Significant effects of overall ANOVA (Holm corrected, partial η²)

| **Effect** | **F** | **df** | **p<sub>(Holm)</sub>** | **η<sup>2</sup>p [95% CI]** | **η<sup>2</sup>g** |
|---|---|---|---|---|---|
| Gender | 23.17 | 1, 3031 | < .001 | .008 [.003, .015] | .001 |
| Time | 4799.83 | 1, 3031 | < .001 | .613 [.594, .630] | .076 |
| Age group × Time | 8.15 | 3, 3031 | < .001 | .008 [.002, .015] | .000 |
| Item | 649.20 | 7.32, 22186.88 | < .001 | .176 [.168, .185] | .105 |
| Gender × Item | 13.43 | 7.32, 22186.88 | < .001 | .004 [.003, .006] | .002 |
| Age group × Item | 8.63 | 21.96, 22186.88 | < .001 | .008 [.005, .010] | .005 |
| Time × Item | 427.32 | 8.71, 26407.08 | < .001 | .124 [.116, .131] | .034 |
| Gender × Time × Item | 4.93 | 8.71, 26407.08 | < .001 | .002 [.001, .002] | .000 |
| Age group × Time × Item | 5.73 | 26.14, 26407.08 | < .001 | .006 [.003, .007] | .001 |
| N = 3039 |  |  |  |  |  |

The overall ANOVA revealed a very large main effect of time (*F*(1, 3031) = 4799.83, *p* < .001, *η²p* = .61), in line with the itemwise results and pairwise t-tests. The time × item interaction was also large (*F*(8.71, 26407.08) = 427.32, *p* < .001, *η²p* = .12), indicating that the magnitude of pre–post change differed between items, which is consistent with the varying effect sizes in the single-item analyses. The main effect of item (*F*(7.32, 22186.88) = 649.20, *p* < .001, *η²p* = .18) reflects differences in overall response levels between items. The effects involving gender or age group were statistically significant in part but small (all *η²p* ≤ .008), for example, a main effect of gender and an age group × time interaction. They are reported in full in Table 5. Taken together, pre–post changes were substantial and varied across items, whereas differences in these changes across age and gender groups were comparatively small (η²p ≤ .016). The overall pre-post trajectories are illustrated in Figure 3.

**Figure 3.**
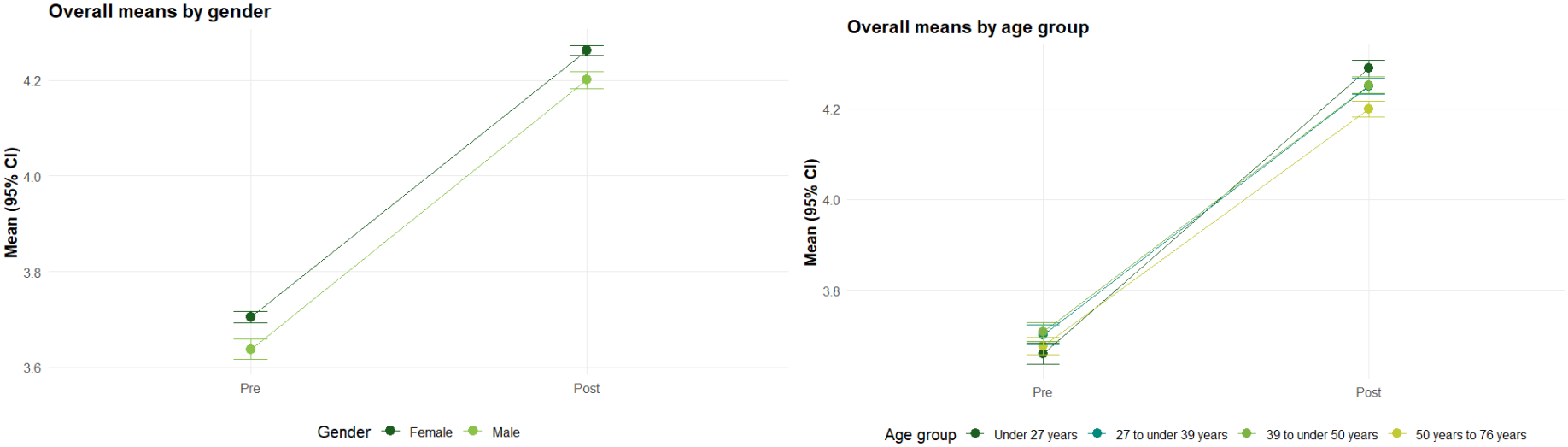
Overall means by gender and age group

### Comparison group

To test whether the observed pre–post changes were attributable to the course, we compared the change scores (post − pre) of the intervention group (*n* = 3085) with those of the comparison group that completed both questionnaires without the intervention (*n* = 82) via Welch’s *t*-tests with Holm correction.

For 11 of the 12 items, the intervention group showed significantly greater improvements than did the comparison group (all *p*_Holm_ ≤ .002), with large differences (*d* = 0.82–1.01) for Items 1, 3, 6 and 7. We found medium differences (*d* = 0.49–0.69) for Items 2, 4, 5 and 9. Only item 11 did not differ between groups (*t*(106.20) = −0.92, *p* = .357, *d* = −0.05) (for all results, see Table 6 and Figure 4).

**Figure 4:**
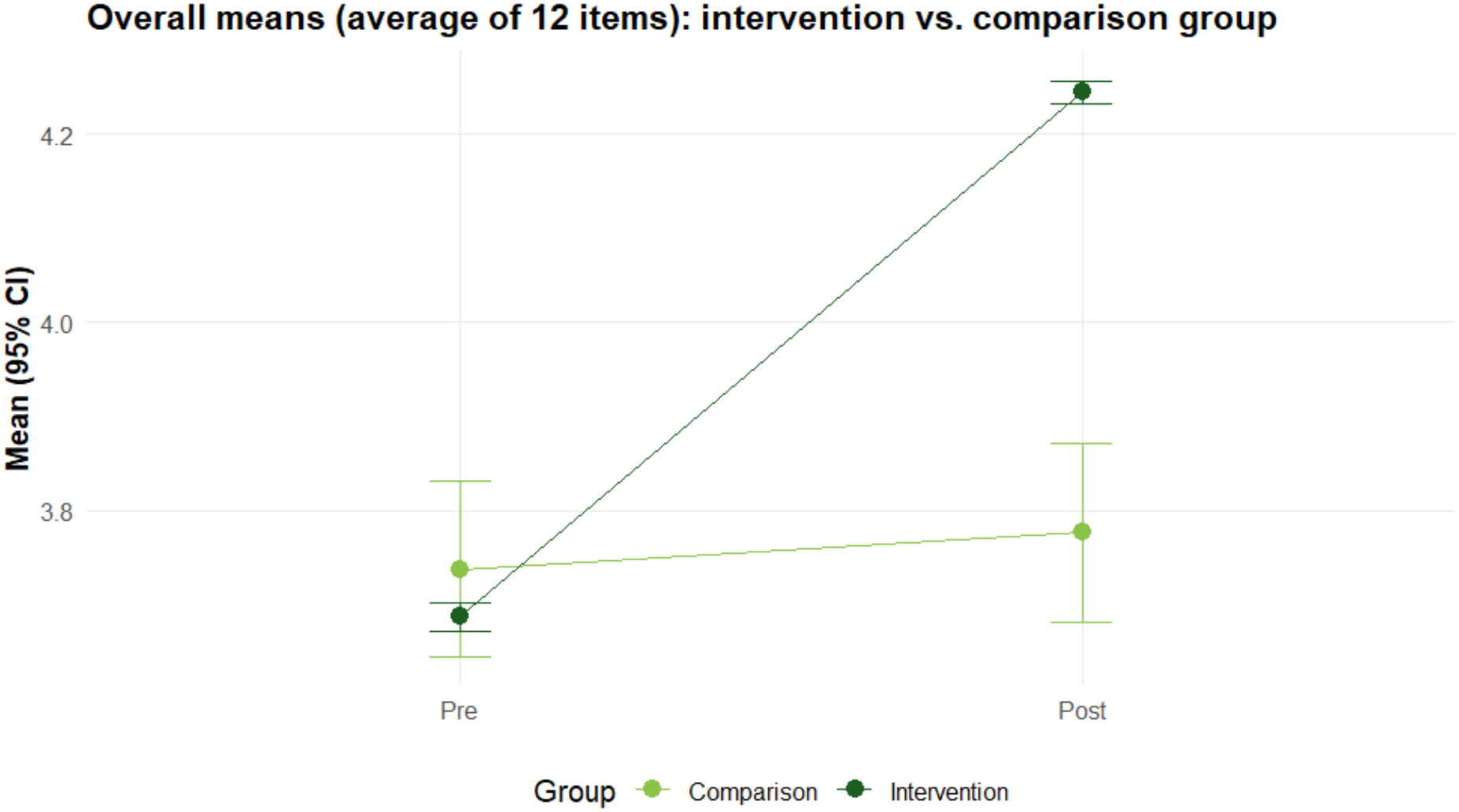
Overall means of the intervention and comparison group

**Table 6:** Results t-tests of the intervention vs. comparison group.

| **Item** | **Δ Intervention** | **Δ Comparison** | **Difference [95%-CI]** | **t (df)** | **p<sub>(Holm)</sub>** | **d [95%-CI]** |
|---|---|---|---|---|---|---|
| 1 | 0.88 | 0.05 | 0.83 [0.68, 0.98] | 11.33 (89.78) | < .001 | 0.92 [0.70, 1.14] |
| 2 | 0.28 | −0.05 | 0.33 [0.21, 0.45] | 5.45 (87.89) | < .001 | 0.49 [0.27, 0.71] |
| 3 | 1.05 | 0.27 | 0.79 [0.60, 0.97] | 8.54 (87.13) | < .001 | 0.82 [0.60, 1.04] |
| 4 | 0.25 | −0.10 | 0.35 [0.22, 0.47] | 5.55 (87.75) | < .001 | 0.51 [0.29, 0.73] |
| 5 | 0.66 | 0.05 | 0.61 [0.49, 0.72] | 10.65 (95.55) | < .001 | 0.69 [0.47, 0.91] |
| 6 | 0.98 | 0.00 | 0.98 [0.83, 1.13] | 12.97 (90.48) | < .001 | 1.01 [0.79, 1.23] |
| 7 | 1.05 | 0.15 | 0.91 [0.74, 1.08] | 10.57 (90.28) | < .001 | 0.83 [0.61, 1.05] |
| 8 | 0.13 | −0.01 | 0.14 [0.06, 0.22] | 3.35 (93.26) | .002 | 0.23 [0.01, 0.45] |
| 9 | 0.60 | 0.09 | 0.51 [0.39, 0.64] | 8.10 (97.35) | < .001 | 0.50 [0.28, 0.72] |
| 10 | 0.41 | −0.05 | 0.46 [0.30, 0.61] | 5.82 (96.33) | < .001 | 0.37 [0.15, 0.59] |
| 11 | −0.09 | −0.04 | −0.06 [−0.17, 0.06] | −0.92 (106.20) | .357 | −0.05 [−0.27, 0.17] |
| 12 | 0.48 | 0.11 | 0.37 [0.20, 0.54] | 4.40 (86.71) | < .001 | 0.43 [0.21, 0.65] |

## Discussion

In this first large-scale evaluation of the HSN program, 3085 course participants and 82 individuals in a comparison group were included. Overall, the findings indicate significant pre-to-post changes across all the items, with predominantly large effect sizes. The magnitude of change varied across items, suggesting that the intervention may have affected different aspects of psychological first aid to varying degrees.

The strongest effects were observed for items that predominantly assess participants’ confidence in providing help. The findings suggest that, after the course, participants perceived themselves as more confident in providing psychological first aid and as having greater knowledge. This is in line with evaluations of other programs that show positive changes in confidence to help and mental health literacy [8, 21, 22]. Item 8 (“*How willing would you be to be friends with H.? [Case Vignette]”; Stigma*) showed a comparatively small effect that may be partly attributable to a ceiling effect, potentially restricting the scope for further improvement. Furthermore, stigma reduction is not a primary objective of the course. It also remains to be determined to what extent stigma is captured by this item, indicating the need for a psychometric evaluation of the items used. Moreover, this finding is consistent with the small effect sizes for stigma reduction reported in the meta-analysis by Morgan et al. [8]. For item 11 (“Feelings like anxiety, sadness and anger are part of life and don’t always require professional treatment”) we observed reduced agreement after course participation. This effect has been unintended and unexpected and requires critical assessment of the course content with respect to this issue.

Age-related differences in pre-to-post changes were statistically significant for several items but generally small in magnitude. These findings suggest some variation in intervention-related changes across age groups, although the overall pattern of change appeared relatively consistent. The absence of substantial differences in pre-post changes across age groups indicates that the course was similarly beneficial for younger and older participants alike, suggesting that its content and format are accessible regardless of participants’ life stage.

With respect to gender, women and men differed in their overall response levels, but no substantial differences in pre-to-post changes were observed, except for Item 5 (“*Meeting a person in mental distress, I can take good care of myself at the same time.”*). For this item, female participants started at a lower level but reached a similar post-intervention level to male participants, indicating greater improvement among women. Similar to the interpretation of the age group findings, the comparable improvements observed for male and female participants suggest that the program does not systematically favor one gender over the other, although women tended to report slightly higher baseline confidence, a pattern that may warrant further investigation in future research. Apart from the exclusion of participants younger than 18 years from the evaluation for formal reasons, no specific eligibility criteria were imposed regarding the composition of the study sample. Thus, the demographic composition of the course participants reflected the demographic characteristics of all the course participants. The findings indicate that the course reached individuals of male, female and diverse genders and from all age groups but substantially more women than men and rather younger individuals than older individuals. This gender and age distribution might partly reflect the settings where courses were offered but also gender- and age-related motivations in the course content. Other reports also often describe the participants in such courses and studies as people who are already very interested in this topic or who work in this field [21].

Finally, third-order interactions between time, age, and gender were negligible, suggesting that the observed patterns of change were largely consistent across age and gender groups. In summary, the findings point to substantial pre-to-post improvements across most of the assessed domains, with relatively small demographic differences in the magnitude of change. The results of the comparison group support these findings of the HSN course, suggesting that the observed improvements reflect the effect of the intervention itself rather than mere repeated exposure to the questionnaire or the passage of time.

### Limitations

Women constituted by far the largest proportion of the study sample, and younger individuals were overrepresented. Future research should investigate how older adults can be reached more effectively by the program. The participants self-selected into the course, which may have resulted in a sample with greater interest in mental health and helping behavior than the general population did.

The assessment was performed with the HSN questionnaire, which was developed for evaluating the HSN program. The main focus of the questionnaire is the assessment of the constructs “confidence to help” and “willingness to help”. Item selection was informed by existing instruments, but the questionnaire still requires validation of its psychometric properties. Cross-validation with established questionnaires will help to put our results in context with results from other psychological first-aid programs. Moreover, given the relatively high baseline scores across all questionnaire items (baseline mean scores for all items >3), potential ceiling effects must be considered in the interpretation of the results.

The comparison group was substantially smaller than the intervention group and differed slightly in age and gender distribution. However, it helps to exclude the possibility that the observed effects are driven purely by nonspecific effects of repeated completion of the questionnaire.

The evaluation of course outcomes relied exclusively on participants’ self-reports. This is an aspect of first aid program studies that is repeatedly and justifiably criticized because it does not allow any statements about the actual trainees’ helping behaviors and the impacts of these behaviors on people experiencing a mental health problem [23, 24]. In addition, follow-up data are needed to evaluate the long-term sustainability of the observed improvements. Similarly, the e-learning course, which is an integral part of the HSN program and is completed only after the two-hour course, was not evaluated in the present study; assessing its contribution requires follow-up data.

## Conclusion

This is the first large-scale evaluation of the efficacy of HSN courses. A strength of this study is the large sample size, which comprises almost all the course participants. Given that the two-hour course represents a comparatively brief and low-threshold intervention, the magnitude of change observed across most items is noteworthy and indicates the potential of the HSN program as a scalable approach to promoting psychological first aid literacy in the general population.

The observed pattern was broadly consistent across age and gender groups, with no substantial differences identified. These subgroup analyses further strengthen the case for the program’s broad applicability. At the same time, younger individuals, particularly women, were overrepresented among the course participants. Future research should focus on the psychometric validation of the HSN questionnaire and on follow-up assessments to examine the sustainability of the observed changes over time.

## Data Availability

The datasets used and/or analysed during the current study are available from the corresponding author on reasonable request.

## Declarations

### Ethics approval and consent to participate

The study was approved by the Ethics Committee of the University of Regensburg on April 26^th^, 2023.

### Consent for publication

All participants were informed about the study purpose, data protection, use of data, publication, and their rights to object. All the participants provided written (digital) consent to participate in the study.

## Authors’ contributions

MS has made substantial contributions to the acquisition, analysis and interpretation of data and drafted the work. JW made substantial contributions to the analysis and interpretation of the data and drafted the work. IR has made substantial contributions to the acquisition and analysis of data. JK and EB made substantial contributions to the acquisition and analysis of the data. CK, SS, RS and PK made substantial contributions to the conception and design of the work. BL made substantial contributions to the conception and design of the work and the interpretation of the data and substantively revised the work. All the authors contributed to the critical revision of the manuscript, provided important comments and suggestions and approved the final version of the manuscript.

## Acknowledgements

We would like to thank all the individuals and organizations who supported and benevolently accompanied this project from the beginning. This applies to the Bavarian State Ministry of Health, Care and Prevention (StMGPP) as well as the Sanddorf Foundation and Conrad Foundation, which provided us with the financial resources to develop the concept presented here. Most importantly, however, we would like to thank all the facilitators and participants who, through their personal commitment and individual motivation, make each HSN course a valuable experience. We trust that all individuals who take part in our courses may use their newly acquired knowledge to foster mutual consideration and compassion.

## Additional files

### A1: Assessment of Statistical Assumptions for Paired t-Tests and ANOVAs

| Item | Δ Skewness | Δ Kurtosis | Skewness (residuals) | Kurtosis (residuals) | Min Levene’s test p-value | Max SD ratio |
|---|---|---|---|---|---|---|
| 1 | 0.46 | -0.06 | -0.46 | 0.23 | 0.022 | 1.04 |
| 2 | 0.28 | 2.22 | -0.76 | 0.99 | < .001 | 1.11 |
| 3 | 0.10 | -0.03 | -0.19 | -0.05 | 0.053 | 1.04 |
| 4 | 0.43 | 1.68 | -0.64 | 1.16 | 0.008 | 1.08 |
| 5 | 0.34 | 0.48 | -0.44 | -0.13 | < .001 | 1.04 |
| 6 | 0.22 | 0.07 | -0.40 | 0.07 | 0.412 | 1.13 |
| 7 | 0.40 | -0.13 | -0.51 | 0.09 | 0.043 | 1.07 |
| 8 | 0.17 | 6.23 | -0.62 | -0.04 | 0.475 | 1.02 |
| 9 | -0.17 | 1.85 | -1.05 | 0.82 | 0.002 | 1.10 |
| 10 | -0.87 | 3.03 | -1.70 | 2.72 | 0.002 | 1.12 |
| 11 | 0.00 | 1.27 | -0.36 | -0.90 | 0.326 | 1.02 |
| 12 | 0.77 | 3.15 | -2.04 | 5.58 | 0.816 | 1.09 |

### A2: Sensitivity-Analysis Itemwise ANOVAs

| Item | Effect | F (excl.) | F (incl.) | p Holm (excl.) | p Holm (incl.) | η<sup>2</sup>p (excl.) | η<sup>2</sup>p (incl.) |
|---|---|---|---|---|---|---|---|
| 1 | Gender | 15.40 | 7.78 | < .001 | .002 | .01 | .01 |
| 1 | Gender × Time | 0.75 | 0.87 | 1.000 | 1.000 | .00 | .00 |
| 2 | Gender | 34.08 | 17.57 | < .001 | < .001 | .01 | .01 |
| 2 | Gender × Time | 3.34 | 1.88 | .543 | 1.000 | .00 | .00 |
| 3 | Gender | 0.38 | 0.70 | 1.000 | 1.000 | .00 | .00 |
| 3 | Gender × Time | 7.90 | 4.71 | .055 | .100 | .00 | .00 |
| 4 | Gender | 44.28 | 22.11 | < .001 | < .001 | .01 | .01 |
| 4 | Gender × Time | 5.74 | 3.57 | .166 | .284 | .00 | .00 |
| 5 | Gender | 25.25 | 12.98 | < .001 | < .001 | .01 | .01 |
| 5 | Gender × Time | 22.05 | 12.69 | < .001 | < .001 | .01 | .01 |
| 6 | Gender | 33.16 | 17.01 | < .001 | < .001 | .01 | .01 |
| 6 | Gender × Time | 0.53 | 0.35 | 1.000 | 1.000 | .00 | .00 |
| 7 | Gender | 16.80 | 8.43 | < .001 | .001 | .01 | .01 |
| 7 | Gender × Time | 1.48 | 1.32 | 1.000 | 1.000 | .00 | .00 |
| 8 | Gender | 1.50 | 0.76 | .881 | 1.000 | .00 | .00 |
| 8 | Gender × Time | 0.26 | 0.26 | 1.000 | 1.000 | .00 | .00 |
| 9 | Gender | 15.74 | 9.03 | < .001 | < .001 | .01 | .01 |
| 9 | Gender × Time | 4.40 | 2.40 | .324 | .814 | .00 | .00 |
| 10 | Gender | 30.57 | 16.33 | < .001 | < .001 | .01 | .01 |
| 10 | Gender × Time | 2.77 | 1.49 | .674 | 1.000 | .00 | .00 |
| 11 | Gender | 1.20 | 2.38 | .881 | .369 | .00 | .00 |
| 11 | Gender × Time | 1.36 | 0.79 | 1.000 | 1.000 | .00 | .00 |
| 12 | Gender | 0.02 | 0.06 | 1.000 | 1.000 | .00 | .00 |
| 12 | Gender × Time | 0.01 | 0.01 | 1.000 | 1.000 | .00 | .00 |

Note. excl. = Female and Male only; incl. = Female, Male, and Diverse. p values are Holm-corrected across the 12 items (separately for each effect). η<sup>2</sup>p = partial eta squared. Participants whose gender was not specified were excluded from all the models.

### A3: Descriptive Statistics: Diverse sample (*n* = 18)

| **Item** | **Pre_M** | **Pre_SD** | **Post_M** | **Post_SD** | **Difference** |
|---|---|---|---|---|---|
| Item1 | 3.39 | 0.92 | 4.06 | 0.64 | 0.67 |
| Item2 | 4.06 | 0.87 | 4.44 | 0.62 | 0.39 |
| Item3 | 3.00 | 1.08 | 3.78 | 1.06 | 0.78 |
| Item4 | 4.00 | 1.08 | 4.06 | 0.94 | 0.06 |
| Item5 | 3.44 | 1.25 | 3.72 | 1.07 | 0.28 |
| Item6 | 3.22 | 1.17 | 4.11 | 0.90 | 0.89 |
| Item7 | 3.61 | 1.29 | 4.39 | 0.85 | 0.78 |
| Item8 | 3.94 | 1.11 | 4.00 | 1.08 | 0.06 |
| Item9 | 4.22 | 0.88 | 4.67 | 0.84 | 0.44 |
| Item10 | 4.39 | 0.85 | 4.67 | 0.97 | 0.28 |
| Item11 | 2.94 | 1.39 | 2.72 | 1.41 | -0.22 |
| Item12 | 4.39 | 0.70 | 4.89 | 0.32 | 0.50 |

### A4: Sensitivity-Analysis Overall ANOVA

| Item | Effect | F (excl.) | F (incl.) | p Holm (excl.) | p Holm (incl.) | η<sup>2</sup>p (excl.) | η<sup>2</sup>p (incl.) |
|---|---|---|---|---|---|---|---|
| 1 | Gender | 23.167 | 15.177 | < .001 | < .001 | .0076 | .0099 |
| 2 | Gender × Age Group | 2.041 | 2.669 | .379 | .090 | .0020 | .0052 |
| 3 | Gender × Time | 0.248 | 0.321 | .905 | 1.000 | .0001 | .0002 |
| 4 | Gender × Age Group × Time | 2.296 | 1.597 | .379 | .575 | .0023 | .0031 |
| 5 | Gender × Item | 13.434 | 7.923 | < .001 | < .001 | .0044 | .0052 |
| 6 | Gender × Age Group × Item | 1.844 | 1.707 | .056 | .022 | .0018 | .0034 |
| 7 | Gender × Time × Item | 4.933 | 2.823 | < .001 | < .001 | .0016 | .0019 |
| 8 | Gender × Age Group × Time × Item | 1.391 | 1.355 | .379 | .225 | .0014 | .0027 |

### A5: Pre-Post Mean changes per Item in the intervention group (gender and age groups) and the comparison group

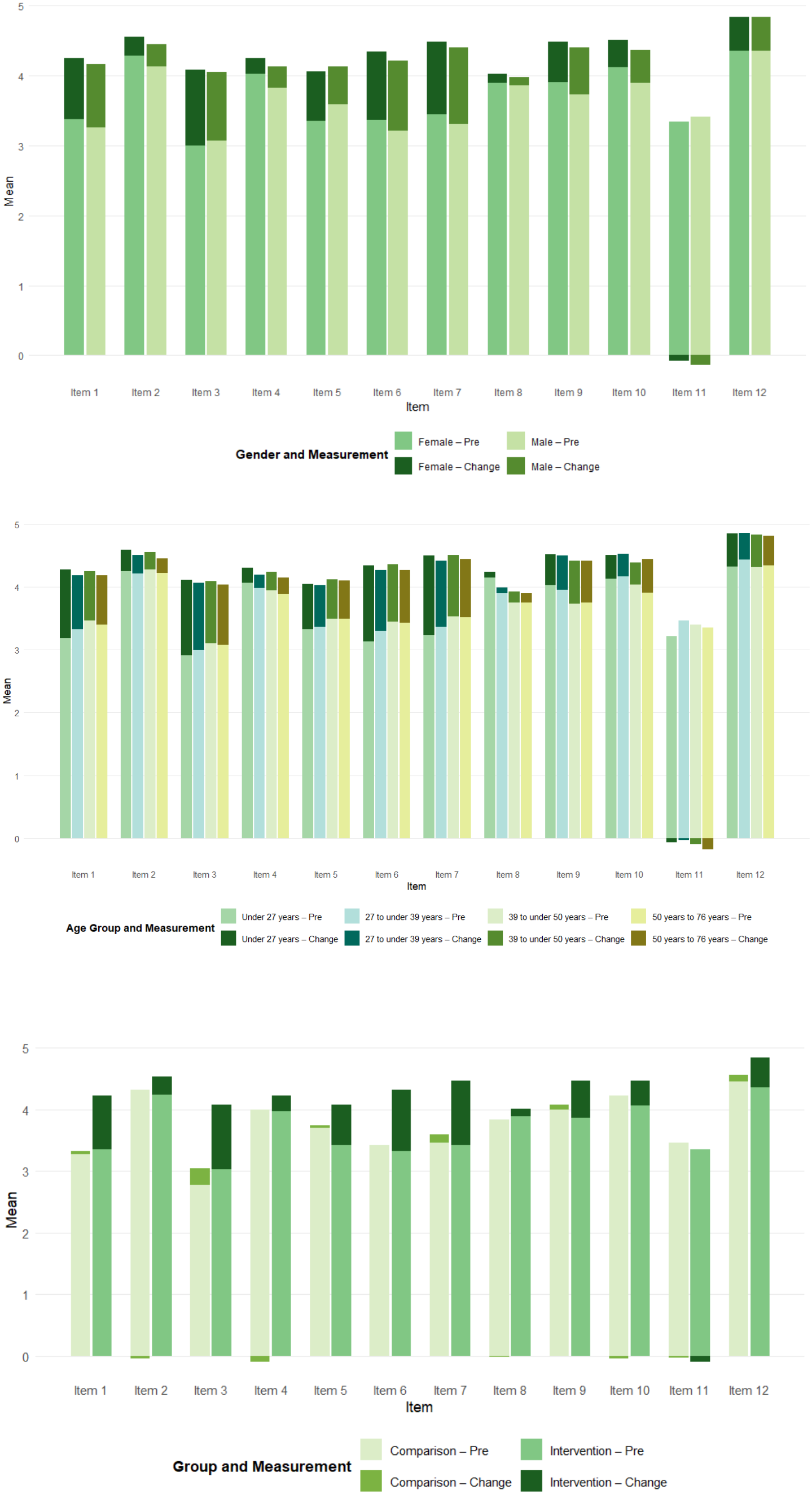

